# “Changing Is Possible, But It Comes at a Cost”: Alcohol Use, Non-Use, and Barriers to Change Among Young People in Kilimanjaro, Tanzania

**DOI:** 10.64898/2026.12.02.26369467

**Authors:** Winfrida C. Mwita, Aldina Mešić, Florida J. Muro, Rune Nathaniel Philemon, Abdulrahaman Kihange, Rosalia Njau, Elizabeth M. Keating, Joao Ricardo Nickenig Vissoci, Catherine A. Staton, Blandina T. Mmbaga, Sia E. Msuya

## Abstract

**Background:** Young people in northern Tanzania experience greater alcohol-related harms, including injuries and physical consequences, than adults, despite drinking less frequently. Emergency department-based brief negotiational interventions (BNIs) have shown promising reductions in drinking frequency and quantity among young people in this setting. However, less is known about the factors influencing alcohol use, supporting non-use, and hindering efforts to reduce or stop drinking, despite their importance in supporting behaviour change. We explored these factors in Kilimanjaro, Tanzania, to inform a brief alcohol intervention and broader alcohol care for this age group.

**Methods:** We conducted semi-structured in-depth interviews with young people aged 18–24 years recruited through purposive maximum-variation sampling from urban and rural settings in Kilimanjaro, Tanzania, in February–March 2026. Data were analysed inductively using codebook-based thematic analysis, followed by deductive mapping of codes to the Capability, Opportunity, Motivation-Behaviour (COM-B) model.

**Results:** We interviewed 24 young people (12 who reported alcohol use in the past 30 days and 12 who reported no alcohol use in the past 12 months). Alcohol use was facilitated by social and physical opportunities, including peer and family influences, workplace norms, and alcohol availability, alongside automatic and reflective motivations related to pleasure, emotional coping, social status, and perceived benefits for occupational functioning. Non-use was supported by psychological capabilities such as refusal skills, social and physical opportunities provided by supportive relationships and purposeful activities, and motivations rooted in personal values, future goals, and concerns about alcohol-related harms. Among those who drank, craving and reliance on alcohol for sleep and coping were motivational barriers to reducing or stopping alcohol use. Social barriers included continued peer persuasion and drinking-centred social and occupational networks, where changing drinking patterns could threaten valued relationships and work-related opportunities.

**Conclusion:** These findings can inform discussions and behaviour-change planning within existing BNIs for young people by highlighting the perceived benefits and consequences of drinking, the potential social and occupational costs of change, and locally identified strategies for sustaining non-use. Young people experiencing craving or relying on alcohol for sleep and coping may require further assessment and appropriate care where alcohol dependence is suspected, while complementary measures addressing alcohol availability and drinking practices in communities and workplaces may also be needed.

## Introduction

Alcohol use is a leading preventable cause of premature death and disability worldwide and is associated with more than 200 diseases and injury conditions (1). In 2019, approximately 2.6 million deaths worldwide were attributable to alcohol consumption, with the World Health Organization (WHO) African region having one of the highest alcohol-attributable mortality rates globally (1). Young people are particularly vulnerable to alcohol-related harm, especially acute consequences such as road traffic injuries, interpersonal violence, and other injuries (1,2). In northern Tanzania, alcohol use is common among patients presenting with injuries and is associated with an increased risk of road traffic and violence-related injuries (3). Evidence from northern Tanzania further shows that young people aged 18-24 years experience greater alcohol-related injury and physical consequences than older adults despite drinking less frequently (4).

The WHO, through its SAFER initiative, which comprises five evidence-based interventions to reduce harmful alcohol use, recommends facilitating access to screening, brief interventions, and treatment (5). Brief Negotiational Interventions (BNIs), grounded in motivational interviewing principles, use a patient-centred approach to support reductions in risky drinking (6). BNIs and related brief motivational interventions have been evaluated in emergency and injury-care settings, where presentation following an injury provides an opportunity to identify and address hazardous alcohol use (7,8). Evidence from these settings suggests that brief interventions can reduce alcohol consumption and alcohol-related harms, although effects are not consistent across outcomes and populations (7,8).

Understanding the behavioural and contextual factors shaping young people’s alcohol use and efforts to change may help strengthen the delivery of BNIs and inform complementary alcohol care responses (9,10). As BNIs involve exploring drinking behaviours, eliciting reasons for change, and negotiating strategies to reduce harmful drinking (6,11), understanding factors influencing alcohol use may help identify motivations and circumstances that influence drinking, while factors supporting non-use may offer insights into protective influences and alternative behaviours that could be considered when developing change plans. Understanding barriers to reducing or stopping drinking may also help anticipate challenges during behaviour change as well as circumstances that may require additional support. To examine these behavioural influences systematically, the Capability, Opportunity, Motivation–Behaviour (COM-B) model provides a framework that conceptualises behaviour as arising from the interaction of capability, opportunity, and motivation and may help identify potential behavioural targets to inform the delivery of BNIs and complementary responses within and beyond clinical care (12).

Studies in Tanzania have examined several dimensions of alcohol use among adolescents and young people, including the social contexts of alcohol initiation among youth aged 15–24 years, social and structural influences on alcohol uptake and use among adolescents, and socio-ecological drivers of alcohol use among adolescent boys (13–16). However, these studies have largely focused on alcohol initiation and use, particularly among adolescents and young men. Less is known about the factors influencing alcohol use, supporting non-use, and hindering efforts to reduce or stop drinking among young women and men aged 18–24 years. Understanding these factors is important for informing alcohol care that addresses not only drinking behaviours but also the circumstances that support non-use or complicate behaviour change. To address this gap, we conducted a qualitative study exploring these behavioural and contextual influences among young people (both active alcohol users and non-users) in Kilimanjaro, Tanzania, to inform alcohol care for this population.

## Materials and Methods

### Study Design and Setting

We conducted a qualitative study in the urban setting of Moshi Municipality and the rural setting of Moshi District Council in Kilimanjaro Region, northern Tanzania. We purposively selected the two settings to capture perspectives of young people from both urban and rural communities. Data were collected from 1 February to 21 March 2026. Kilimanjaro Region has some of the highest reported levels of alcohol consumption in Tanzania and has been the setting for several studies documenting alcohol use, hazardous drinking, and alcohol-related harm among young people and injury patients (3,4,17). The study was undertaken as formative research to inform alcohol care for young people in Northern Tanzania.

### Participant Selection and Recruitment

Eligible participants were individuals aged 18–24 years residing in Moshi. We used purposive maximum variation sampling to recruit participants with diverse experiences related to alcohol use and to capture variation by sex, educational status (in-school and out-of-school youth) and area of residence.

Participants were recruited from educational institutions and community settings to ensure representation of both in-school and community-based youths. Community recruitment was conducted in locations commonly frequented by young people, including informal youth gathering spaces (*vijiwe*), workplaces such as salons, garages, and car washes, and transport hubs used by motorcycle and three-wheeled motorised taxi (*bajaji*) drivers. Venue selection was guided by a systematic effort to capture young people from diverse social, educational, and occupational backgrounds. Potential participants were approached directly by trained research staff and screened for eligibility prior to enrolment. No eligible participant declined participation.

To capture contrasting perspectives, participants were recruited from two groups: alcohol users and non-users. Alcohol users were defined as individuals who reported consuming alcohol within the 30 days preceding the interview, consistent with commonly used measures of current alcohol use among adolescents and young adults (4). Non-users were defined as individuals who reported no alcohol consumption within the previous 12 months. This group included both lifetime abstainers and former drinkers who had remained abstinent for at least 12 months. These definitions were used to distinguish current alcohol use from sustained non-use. Sampling sought approximately equal numbers from each group to maximise contrast between alcohol use and non-use.

### Data Collection

Data were collected using in-depth interviews. Separate interview guides for alcohol users and non-users were developed based on study objectives and literature on youth alcohol use and behaviour change (16,18,19). The guides covered social and contextual influences on drinking, factors supporting non-use, barriers to reducing or stopping alcohol use, and perspectives on alcohol-related support, with questions tailored to each group. The guides were piloted with two eligible participants and refined to improve question clarity and flow. As these modifications did not alter the substantive focus of the interviews, pilot interviews were retained in the final analysis.

Interviews were conducted in Swahili by two trained research assistants with prior qualitative experience. Interviews were conducted in private locations selected to ensure confidentiality and participant comfort and lasted approximately 45–60 minutes. Only the participant and interviewer were present during interviews, and no repeat interviews were conducted. All interviews were audio-recorded with participants’ consent, and field notes were maintained to document contextual observations, non-verbal cues, and interviewer reflections. Debriefing meetings were held to review interview quality, discuss emerging findings, and identify areas requiring further exploration.

Audio recordings were transcribed verbatim in Swahili by two independent transcribers and translated into English by bilingual translators. AK conducted quality assurance checks on four randomly selected transcripts by comparing audio recordings, transcripts, and translated versions. Transcripts were reviewed by bilingual researchers to ensure accuracy and preservation of meaning before analysis. Transcripts were not returned to participants for review.

We initially targeted 24 participants, aiming to recruit approximately 12 alcohol users and 12 non-users, while seeking variation by sex, educational status and urban/rural residence. Data collection and preliminary analysis occurred concurrently, with emerging findings reviewed during daily debriefing meetings. Thematic saturation was assessed during these debriefings and was considered achieved when interviews conducted towards the end of data collection yielded no substantially new themes.

### Research Team and Reflexivity

WCM, a female researcher and medical doctor with experience in alcohol and injury research, led the development of the interview guide, which was reviewed and refined by SEM, BM, CS, and FM. Two trained research assistants (one male and one female) with prior qualitative research experience and no pre-existing relationship with participants conducted the interviews, under the supervision of WCM and a senior female qualitative researcher.

WCM led the analysis, with emerging findings and interpretations discussed within the research team and multidisciplinary supervisory team to identify potential assumptions and consider alternative explanations of participants’ accounts.

### Data Analysis

Data were analysed using an inductive, codebook-based thematic analysis approach informed by Braun and Clarke (20). Transcripts were managed and coded in NVivo version 15 (Lumivero, Denver, CO, USA). Analysis began with familiarisation with the transcripts, from which an initial codebook was developed inductively. WCM and RN independently coded an initial subset of transcripts using the initial codebook. Coding differences were discussed and resolved through consensus, informing refinement of the codebook and clarification of code definitions. AM reviewed the coding framework and provided ongoing methodological oversight throughout the analytic process. The agreed coding framework was then used by WCM and RN to code the remaining transcripts, while allowing for the addition of new codes where necessary.

Codes were subsequently organised into themes and subthemes. Emerging themes and their interpretations were reviewed and discussed with AM, FJM, RNF, and SEM during analysis and following the initial drafting of the Results section. Their feedback informed further refinement of the thematic structure and interpretation of the findings. Following the inductive thematic analysis, we deductively mapped the identified codes to the Capability, Opportunity, Motivation Behaviour (COM-B) model (12).

### Ethical Considerations

Ethical approval was obtained from the KCMC University Ethics Committee (Certificate #2708) and the Tanzanian National Institute for Medical Research (NIMR/HQ/R.8a/Vol.IX/4839). Written informed consent was obtained from all participants prior to participation. Participants were informed about the study objectives, the voluntary nature of participation, their right to decline answering any question, and their right to withdraw from the study at any time without penalty. To protect participant confidentiality, interviews were conducted in private settings, audio recordings and transcripts were de-identified, and all study data were stored on password-protected devices accessible only to authorised members of the research team. Quotations presented in this manuscript are identified using study codes rather than personal identifiers.

## Results

### Participant Characteristics

A total of 24 young people aged 18–24 years participated in the study, with a median age of 20 years. This included 12 alcohol users and 12 non-users. Sixteen (66.7%) were male, and 10 (41.7%) were students. Fourteen (58.3%) participants resided in Moshi Municipality and 10 (41.7%) in Moshi District Council (Table **1**).

**Table 1:**
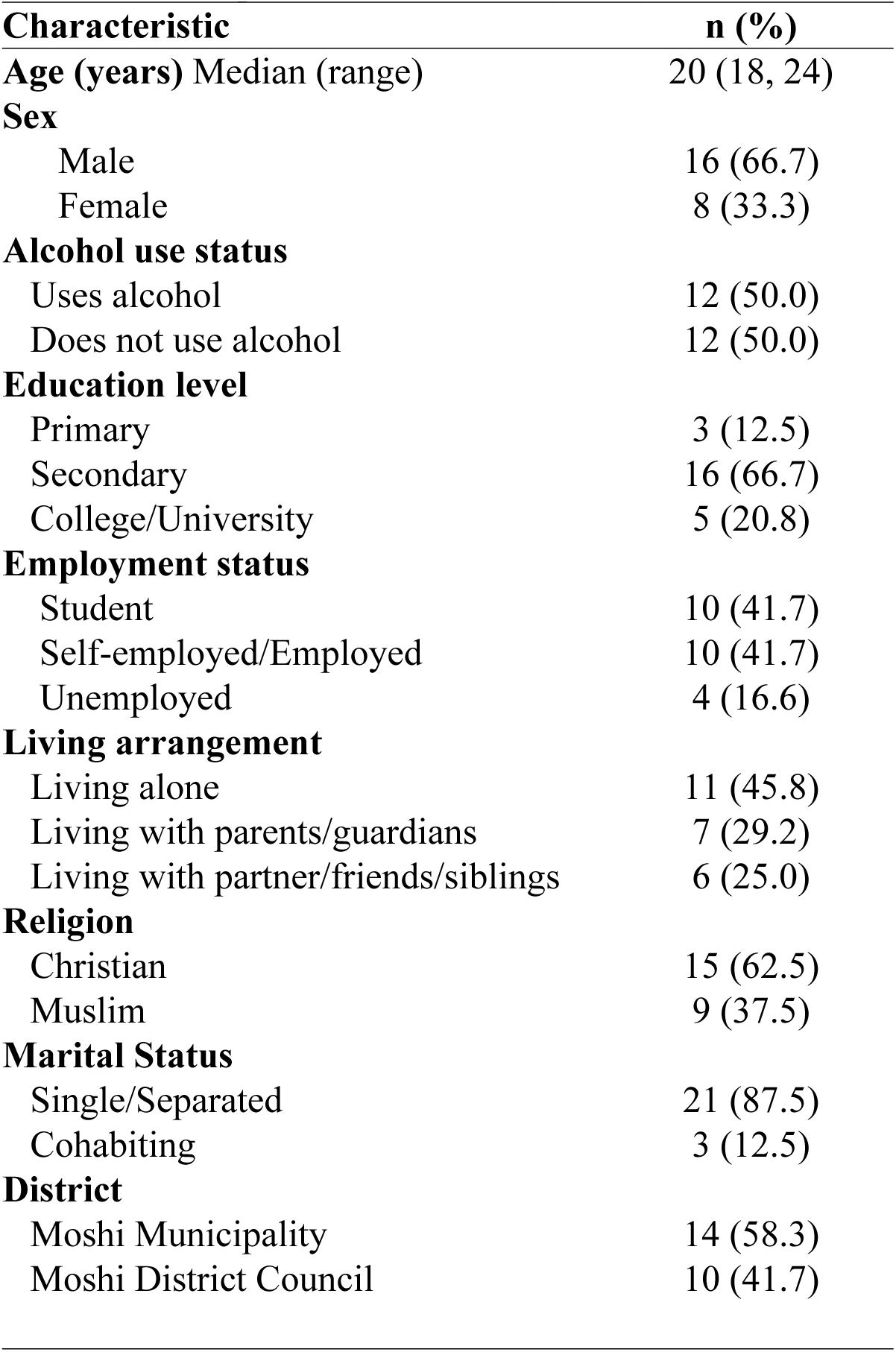
Participant Characteristics (N=24)

### Factors influencing alcohol use

Six themes were identified as factors influencing alcohol use among young people: peer influence and social belonging; emotional distress and coping; recreational drinking and social pleasure; identity construction and social positioning; family and interpersonal influences; and environmental and structural influences (Table 2; Table S1 in S1 Appendix). Mapping the underlying codes to COM-B identified Opportunity and Motivation as the predominant components associated with alcohol use (Table 2).

**Table 2:** Thematic framework of factors influencing alcohol use among young people and COM-B mapping.

| **Theme** | **Sub-theme** | **Low-level code** | **COM-B domain** | **Mapping rationale** |
|---|---|---|---|---|
| **Peer Influence and Social Belonging** | *Direct peer influence* | 1.1.1 Coercion | O-SO | Direct pressure from others within the social context |
|  |  | 1.1.2 Persuasion and invitations | O-SO | Encouragement from others within the social context |
|  |  | 1.1.3 Negative social labelling | O-SO | Fear of negative social judgement from peers |
|  |  | 1.1.4 Reassurance/minimisation of harm | M-RM | Alcohol is perceived as low-risk or beneficial |
|  | *Indirect peer influence* | 1.2.1 Peer modelling | O-SO | Observation of alcohol use by peers |
|  |  | 1.2.2 Seeking social acceptance | O-SO | Drinking is expected for group participation |
|  | *Facilitative peer influence* | 1.3.1 Peer provision of alcohol | O-PO | Alcohol is made readily available by peers |
| **Emotional Distress and Coping** | *Livelihood and financial stress* | 2.1.1 Employment and livelihood insecurity | M-AM | Alcohol is used to cope with unemployment and job insecurity |
|  |  | 2.1.2 Debt anxiety | M-AM | Alcohol is used to cope with debt-related stress |
|  |  | 2.1.3 Unstructured time and idleness | O-PO | Unstructured time creates opportunities for drinking |
|  |  | 2.1.4 Inability to meet basic cost of living needs | M-AM | Alcohol is used to cope with unmet basic needs |
|  |  | 2.1.5 Hopelessness related to economic hardship | M-AM | Alcohol is used to escape feelings of hopelessness |
|  | *Interpersonal distress* | 2.2.1 Relationship breakup | M-AM | Used to cope with breakup-related distress |
|  |  | 2.2.2 Interpersonal conflicts | M-AM | Used to cope with distress following conflicts with others |
| **Recreational Drinking and Social Pleasure** | *Pleasure and enjoyment* | 3.1.1 Drinking for pleasure | M-AM | Used to enhance positive emotions and enjoyment |
|  |  | 3.1.2 Financial surplus | O-PO | Disposable income increases access to alcohol |
|  | *Situational opportunities for drinking* | 3.2.1 Sports entertainment | O-PO | Sporting events create opportunities for alcohol consumption |
|  |  | 3.2.2 Celebrations and social events | O-PO | Celebratory events create opportunities for alcohol consumption |
|  |  | 3.2.3 University/college stipend payments | O-PO | Stipend payment increases financial access to alcohol |
|  |  | 3.2.4 Post-examination periods | O-PO | Post-exam periods provide time and opportunity for drinking |
|  |  | 3.2.5 Reduced parental supervision and increased autonomy | O-SO | Freedom from parental supervision creates opportunities for drinking |
| **Identity Construction and Social Positioning** | *Social status and gender expectations* | 4.1.1 Gendered expectations and manhood | M-RM | Alcohol use is linked to masculine identity |
|  |  | 4.1.2 Social prestige and status | M-RM | Alcohol is used to signal wealth and social standing |
|  | *Social confidence* | 4.2.1 Perceived enhancement of social confidence | M-RM | Alcohol is perceived to enhance confidence and social interaction |
| **Family and Interpersonal Influences** | *Family modelling and exposure* | 5.1.1 Observational learning and home normalisation | O-SO | Family drinking behaviour normalises alcohol use |
|  |  | 5.1.2 Alcohol use in cultural and family occasions | O-SO | Cultural traditions create socially accepted contexts for use |
|  | *Romantic partner dynamics* | 5.2.1 Partner modelling and persuasion | O-SO | Romantic partner behaviour and expectations encourage alcohol use |
| **Environmental and Structural Influences** | *Physical availability and accessibility* | 6.1.1 Retail proximity and outlet density | O-PO | Easy access increases opportunities for use |
|  | *Community normalisation* | 6.2.1 Drinking viewed as normal community behaviour | O-SO | Community norms normalise alcohol use |
|  | *Workplace influences* | 6.3.1 Workplace drinking norms | O-SO | Workplace norms encourage alcohol use |
|  |  | 6.3.2 Perceived occupational benefits of alcohol | M-RM | Alcohol is perceived to help meet occupational demands |
|  | *Media and digital influences* | 6.4.1 Social media influence | O-SO | Alcohol-related social media content encourages social comparison and imitation of drinking behaviours |

**Abbreviations:** COM-B, Capability, Opportunity, Motivation and Behaviour; C-PC, Psychological Capability; O-SO, Social Opportunity; O-PO, Physical Opportunity; M-RM, Reflective Motivation; M-AM, Automatic Motivation

Peer through direct and indirect pressure, as well as by facilitating access to alcohol. This included direct pressure and repeated invitations to drink, as well as expectations that drinking was necessary to belong to a peer group. Participants described being negatively labelled when they declined to drink and feeling different from peers who drank. One participant captured this influenced alcohol use pressure simply: “If I don’t drink, I look like a snitch” (Non-user, female, unemployed). Peers also encouraged drinking by portraying alcohol as harmless or its effects as temporary, thereby minimising perceived risks. Observing peers drinking and appearing to enjoy themselves encouraged experimentation. Peers also facilitated drinking by purchasing or providing alcohol at gatherings.

Alcohol was also used to cope with emotional distress and economic difficulties. Participants described drinking in the context of unemployment and livelihood insecurity, debt, difficulty meeting basic needs, financial losses, relationship breakdowns, and interpersonal conflict.

For some, alcohol provided temporary relief from persistent worry and distress. One participant linked drinking directly to economic hardship: “I know it is just my poverty that makes me drink alcohol. When I remember the pain of the money I invested and lost in farming, I get thoughts that maybe I should just kill myself. Now, when I drink alcohol and fall asleep, I forget” (Alcohol user, male, bajaji driver). Others described turning to alcohol following relationship breakdowns, as one participant explained: “It was a heartbreak, and during that period I drank heavily… you feel like only drinking can help you” (Alcohol user, female, grocery store worker).

Beyond coping with distress, participants described drinking for pleasure and enjoyment. One participant explained, “the problem is if you sit in a place like that and don’t use alcohol, you won’t have the vibe… there will be no vibe” (Alcohol user, female, student). Sporting events, celebrations and post-examination periods provided occasions for drinking, while disposable income and university stipend payments made it more affordable. Freedom from parental supervision, particularly at college, provided additional opportunities for drinking.

Alcohol use also reflected identity and social positioning, including expectations of masculinity, displays of social status, and beliefs that drinking enhanced social confidence. As one participant described, “When someone posts expensive alcohol, they want to show that they have money or that they belong to social circles that have the money to buy those kinds of drinks; they drink for status” (Alcohol user, female, grocery store worker). Others described alcohol as reducing shyness and increasing confidence in social interactions. One participant explained, “I cannot bring myself to talk to anyone unless I have had a drink. I have to go back inside for a bit, have a drink, and only then can I face them” (Alcohol user, male, bajaji driver).

Family and romantic relationships influenced alcohol use through exposure and interpersonal expectations. Within romantic relationships, participants described adopting a partner’s drinking behaviour or drinking to impress them. As one participant explained, “My man drinks, and I love him. I would want to impress him, so I must drink so that we are both on the same level” (Alcohol user, female, student). Within families, observing other people drink and encountering alcohol during cultural and family occasions further normalised its use.

The wider environment shaped both access to alcohol and the contexts in which it was used. Participants described alcohol as readily available through retail outlets and entertainment venues, while community and workplace norms normalised drinking. Workplace expectations also encouraged drinking. As one participant explained, “Customers ask, ’How can you be selling beer when you don’t drink it yourself? Try it.’ … The pressure is that you either drink to keep your job, or you quit” (Alcohol user, female, grocery store worker).

Others perceived alcohol as helping them perform certain work activities. A commercial transport driver described using alcohol to gain confidence to collect passengers from a restricted location: “If I’ve taken a quick shot, I can go to the zebra crossing at the main bus stand and load passengers even though LATRA and the police are usually there… alcohol gives me the nerve to do it anyway” (Alcohol user, male, bajaji driver). Another participant described drinking during cold overnight shifts: “The cold is sometimes intense around 3:00 or 4:00 a.m, so you tell yourself, ’Let me get some hard liquor to keep myself warm’” (Alcohol user, male, car wash).

Social media extended these influences beyond physical drinking settings. Participants described seeing alcohol-related content on social media and wanting to reproduce the images and social identities they observed online. One participant explained, “There are things like Snapchat or TikTok where people post alcohol a lot. As students, we love to show off and flex online. So, when we see those posts, you tell yourself, ‘Why can’t I do that too?’ You get the desire to take photos and post them as well so that people can see you” (Alcohol user, female, student).

Social Opportunity included peer and relationship influences, family and community norms, workplace practices, and social media influence, while Physical Opportunity reflected alcohol availability and opportunities for drinking, including disposable income, unstructured time, and social occasions. Automatic Motivation encompassed drinking for pleasure and to cope with emotional distress, whereas Reflective Motivation included beliefs that minimised alcohol-related harm and perceptions of drinking as enhancing masculinity, social status, confidence and occupational functioning. No identified influences on alcohol use were mapped to Capability.

### Factors influencing alcohol non-use

Five themes characterised factors supporting alcohol non-use: structured and purposeful engagement; social acceptance and boundaries; personal values, identity, and self-control; fear of alcohol-related consequences; and family and religious influences (Table 3; Table S2 in S1 Appendix). The COM-B mapping identified influences across all three components: Capability, Opportunity, and Motivation (Table 3).

**Table 3:** Thematic framework of factors supporting alcohol non-use among young people and COM-B mapping.

| **Theme** | **Sub-theme** | **Low-level code** | **COM-B domain** | **Mapping rationale** |
|---|---|---|---|---|
| **Structured and Purposeful Engagement** | *Alternative recreational activities* | 1.1.1 Gaming and entertainment | M-AM | Gaming provides an alternative source of enjoyment and reward |
|  |  | 1.1.2 Sports and physical activities | O-PO | Participation in sports reduces idle time and opportunities for alcohol use |
|  | *Productive engagement* | 1.2.1 Education and academic commitments | M-RM | Educational commitments encourage avoidance of alcohol use |
|  |  | 1.2.2 Work, vocational training, and income-generating activities | O-PO | Work and vocational activities reduce idle time available for alcohol use |
| **Social Acceptance and Boundaries** | *Peer influences* | 2.1.1 Avoiding alcohol-using peer groups | O-SO | Avoiding alcohol-using peers reduces exposure to drinking influences |
|  |  | 2.1.2 Peer acceptance and support for non-drinking | O-SO | Supportive peers respect and accommodate decisions not to drink |
|  | *Avoidance of drinking environments* | 2.2.1 Avoiding high-risk drinking environments | O-PO | Avoiding high-risk drinking environments reduces exposure to alcohol-related cues |
|  | *Alcohol refusal* | 2.3.1 Direct verbal refusal | C-PC | Direct refusal skills enable resistance to alcohol-related peer pressure |
| **Personal Values, Identity, and Self -Control** | *Personal values and self-control* | 3.1.1 Self-awareness and self-control | M-RM | Valuing clear thinking and self-control discourages alcohol use |
|  |  | 3.1.2 Personal commitment | M-RM | A firm personal commitment supports resistance to alcohol use |
|  |  | 3.1.3 Social respectability and reputation | M-RM | Desire to maintain social respectability discourages alcohol use |
|  | *Future orientation and responsibilities* | 3.2.1 Future goals and responsibilities | M-RM | Future goals and responsibilities encourage avoidance of alcohol use |
|  |  | 3.2.2 Athletic identity and performance | M-RM | Desire to maintain athletic performance discourages alcohol use |
|  |  | 3.2.3 Future family roles | M-RM | Anticipated family responsibilities motivate intentions to stop drinking |
|  | *Personal dislike of alcohol* | 3.3.1 Dislike of alcohol taste | M-AM | Dislike of alcohol taste discourages alcohol use |
| **Fear of Alcohol-Related Consequences** | *Witnessing alcohol-related harms* | 4.1.1 Illness, addiction, and death, among others | M-RM | Witnessing alcohol-related harms discourages alcohol use |
|  |  | 4.1.2 Family conflict and behavioural harms | M-RM | Observed family and behavioural harms discourage alcohol use |
|  | *Perceived personal risks* | 4.2.1 Fear of health consequences | M-RM | Fear of health consequences discourages alcohol use |
|  |  | 4.2.2 Fear of financial consequences | M-RM | Concerns about financial consequences discourage alcohol use |
| **Family and Religious Influences** | *Family upbringing and parental influence* | 5.1.1 Strict parenting and parental monitoring | O-SO | Parental monitoring discourages alcohol use |
|  |  | 5.1.2 Active parental counselling and guidance | O-SO | Parental guidance discourages alcohol use |
|  |  | 5.1.3 Family expectations and family reputation | M-RM | Desire to uphold family expectations discourages alcohol use |
|  | *Family norms* | 5.2.1 Family non-drinking norms | O-SO | Exposure to non-drinking family members reinforces alcohol-free behaviour |
|  | *Religious beliefs and practices* | 5.3.1 Religious teachings and spiritual beliefs | M-RM | Religious teachings and spiritual beliefs discourage alcohol use |

**Abbreviations:** COM-B, Capability, Opportunity, Motivation and Behaviour; C-PC, Psychological Capability; O-SO, Social Opportunity; O-PO, Physical Opportunity; M-RM, Reflective Motivation; M-AM, Automatic Motivation

Structured and purposeful engagement supported non-use by providing alternatives to drinking and reducing unstructured time. Participants described education, employment, vocational activities, and sports as keeping them occupied, while academic commitments, such as preparing for examinations, provided reasons to avoid alcohol. Recreational activities also offered alternative sources of enjoyment: “…my ultimate high is playing PlayStation” (Non-user, male, clothing broker).

Social acceptance and boundaries supported alcohol non-use through different social experiences and responses to drinking influences. Participants described friends who respected and accommodated their decisions not to drink, allowing them to maintain social relationships without consuming alcohol. Others avoided alcohol-using peers and drinking environments or directly refused alcohol when pressured. One participant described how friends accommodated his decision: “I can just order a soda, or they might even say themselves, ’Since you don’t drink this, let us order a soda for you’” (Non-user, male, construction worker).

Personal values, identity, and self-control shaped decisions to remain alcohol-free. Participants valued clear thinking and self-control and described a firm personal commitment to avoiding alcohol, even when surrounded by people who drank. One participant explained, “I have observed that as soon as someone drinks, they lose focus on their responsibilities and goals. So, I decided it was better to concentrate on my life and avoid alcohol entirely” (Non-user, female, student). Non-use was also linked to social reputation, anticipated family responsibilities, athletic performance, and dislike of alcohol taste.

Witnessing alcohol-related harms and fear of alcohol-related consequences discouraged drinking. Participants described illness, death, family conflict, behavioural harms, and financial losses associated with drinking. Family experiences were particularly influential: “Once he drinks and returns home, everyone lives in a constant state of anxiety… Because of what I have seen in my father, I grew to deeply hate alcohol” (Non-user, female, student). Participants also expressed concerns about their own health and the financial costs of drinking. One participant calculated that four beers a day would cost eight thousand Tanzanian shillings, money that “you can use to do something meaningful instead” (Non-user, female, lawyer).

Family and religious influences supported alcohol non-use through parental monitoring and guidance, family expectations, non-drinking family norms, and religious beliefs. Participants described how family expectations shaped their decisions not to drink. One participant explained, “I feel that if I became a drunkard, I would bring shame to my family” (Non-user, male, bodaboda rider). Religious teachings also played a role. Referring to sermons at the mosque, one participant explained that “you cannot pray while you have alcohol in your body, it becomes unclean (najis)” (Non-user, male, bus conductor).

Psychological Capability was reflected in refusal skills; Social Opportunity in peer relationships, parental guidance, and family norms; and Physical Opportunity in purposeful activities and avoidance of drinking environments. Reflective Motivation included personal commitments, future goals, anticipated consequences, and family and religious values, whereas Automatic Motivation reflected alternative sources of enjoyment and dislike of alcohol taste.

### Barriers to reducing or stopping alcohol use

Participants recognised that reducing or stopping alcohol use was possible but faced barriers to change. As one participant reflected, “For us young people, change is possible, but it comes at a cost” (Alcohol user, male, car wash). Four themes emerged: craving, perceived dependence, and loss of control; social pressure and reputational penalties; entrapment in drinking networks; and psychological reliance and emotional distress (Table 4; Table S3 in S1 Appendix). The COM-B mapping identified Automatic Motivation and Social Opportunity as the predominant domains associated with barriers to reducing or stopping alcohol use (Table 4).

**Table 4:** Thematic framework of barriers to reducing or stopping alcohol use among young people and COM-B mapping.

| **Theme** | **Sub-theme** | **Low-level code** | **COM-B domain** | **Mapping rationale** |
|---|---|---|---|---|
| **Craving, Perceived Dependence, and Loss of Control** | *Physiological and psychological dependence* | 1.1.1 Craving and urges to drink | M-AM | Cravings create automatic impulses that sustain alcohol use |
|  |  | 1.1.2 Perceived inability to function without alcohol | M-AM | Perceived need for alcohol to function hinders attempts to stop drinking |
|  |  | 1.1.3 Reliance on alcohol for sleep | M-AM | Perceived need for alcohol to sleep hinders attempts to stop drinking |
|  |  | 1.1.4 Perceived inability to quit | M-RM | Belief that quitting is not possible undermines motivation to stop drinking |
| **Social Pressure and Reputational Penalties** | *Active peer pressure* | 2.1.1 Persistent peer persuasion | O-SO | Continued peer pressure undermines attempts to stop drinking |
|  |  | 2.1.2 Persistent social pursuit after attempts to stop drinking | O-SO | Active pursuit by drinking peers undermines attempts to stop drinking |
|  |  | 2.1.3 Difficulty breaking away from drinking peers | O-SO | Close ties with drinking peers make stopping drinking difficult |
|  | *Fear of social consequences* | 2.2.1 Group suspicion and social exclusion | O-SO | Fear of social exclusion discourages attempts to stop drinking. |
| **Entrapment in Drinking Networks** | *Alcohol-saturated environment* | 3.1.1 Widespread community drinking | O-SO | Widespread drinking within the community normalises continued alcohol use |
|  |  | 3.1.2 Exposure to drinking environments | O-PO | Exposure to drinking environments facilitates continued alcohol use |
|  |  | 3.1.3 Economic opportunities tied to drinking networks | O-SO | Economic opportunies tied to drinking networks sustain alcohol use |
|  |  | 3.1.4 Embedded in alcohol-using networks | O-SO | Social networks dominated by alcohol users hinder attempts to stop drinking |
| **Psychological Reliance and Emotional Distress** | *Reliance on alcohol for social functioning* | 4.1.1 Alcohol for social confidence | M-RM | Reliance on alcohol to reduce social inhibition reinforces continued alcohol use |
|  | *Distress during unstructured time* | 4.2.1 Stress during periods of inactivity | M-AM | Stress during inactivity reinforces drinking as a coping strategy, hindering attempts to reduce or stop |

**Abbreviations:** COM-B, Capability, Opportunity, Motivation and Behaviour; C-PC, Psychological Capability; O-SO, Social Opportunity; O-PO, Physical Opportunity; M-RM, Reflective Motivation; M-AM, Automatic Motivation

Participants described craving as a challenge to stopping alcohol use, even when they intended to quit: “Even if you tell everyone that you are quitting, one day you will still crave it yourself; that is where the real challenge comes in” (Alcohol user, male, car wash). Others described difficulty functioning without alcohol, including reliance on it for sleep. One participant explained, “If I didn’t, I would not sleep at all. I would even start up my bajaji at two in the morning to go and get a drink” (Alcohol user, male, bajaji driver). Some also expressed a sense of resignation about their ability to stop drinking. One participant recalled a friend saying, “We have already been bewitched into this habit. We will never stop” (Alcohol user, male, bajaji driver).

Stopping or reducing alcohol use could also come at a social cost. Participants described friends who continued to persuade them to drink, sought them out when they tried to stay away, and made it difficult to break away from drinking groups. For some, separation from drinking peers was so difficult that they considered moving away: “It has got to the point where I think about moving to a different region entirely to start fresh, just to get away from the people I’ve become accustomed to” (Alcohol user, male, car wash). Attempts to stop drinking could also provoke suspicion and social exclusion. One participant explained, “If you suddenly decide to quit, your peers start asking, ‘Why has he changed?’ ‘Why isn’t he drinking?’ ‘He must be the one who will leak information about us.’ A person quickly feels sidelined and rejected by the group” (Alcohol user, male, student).

Alcohol use was embedded within the places participants frequented, the people they worked with, and, in some cases, opportunities to earn a living. Familiar drinking environments could draw participants back to alcohol, while withdrawing from drinking groups risked exclusion from work-related activities. As one participant explained, “If you quit alcohol within the group, they will sideline you. Once they sideline you, there are certain activities they won’t involve you in, which sometimes are work-related. So, in the end, you just have to go along with them and do what they do” (Alcohol user, male, student). Some participants described relying on alcohol to overcome shyness and interact with others, making it difficult to stop drinking. Others described restlessness and worry during periods of inactivity, particularly at night, which could reinforce drinking as a means of coping with distress.

Automatic Motivation included craving, perceived inability to function without alcohol, reliance on alcohol for sleep, and stress during periods of inactivity. Social Opportunity included persistent peer persuasion, difficulty breaking away from drinking peers, group suspicion and social exclusion, widespread community drinking, and social and work-related drinking networks. Physical Opportunity reflected exposure to drinking environments, while Reflective Motivation included perceived inability to quit and reliance on alcohol for social confidence.

## Discussion

Our findings suggest that alcohol use among young people was shaped by social and environmental opportunities and the perceived emotional, social, and functional benefits of drinking. Non-use was actively maintained through refusal skills, supportive relationships, structured activities, and personally meaningful values and goals. Barriers to reducing or stopping drinking arose when alcohol was embedded in social and occupational networks or relied on for coping, sleep, and social functioning. COM-B mapping indicated that Opportunity and Motivation predominated in alcohol use and barriers to change, whereas sustained non-use drew on Capability, Opportunity, and Motivation (Fig 1).

**Fig 1.**
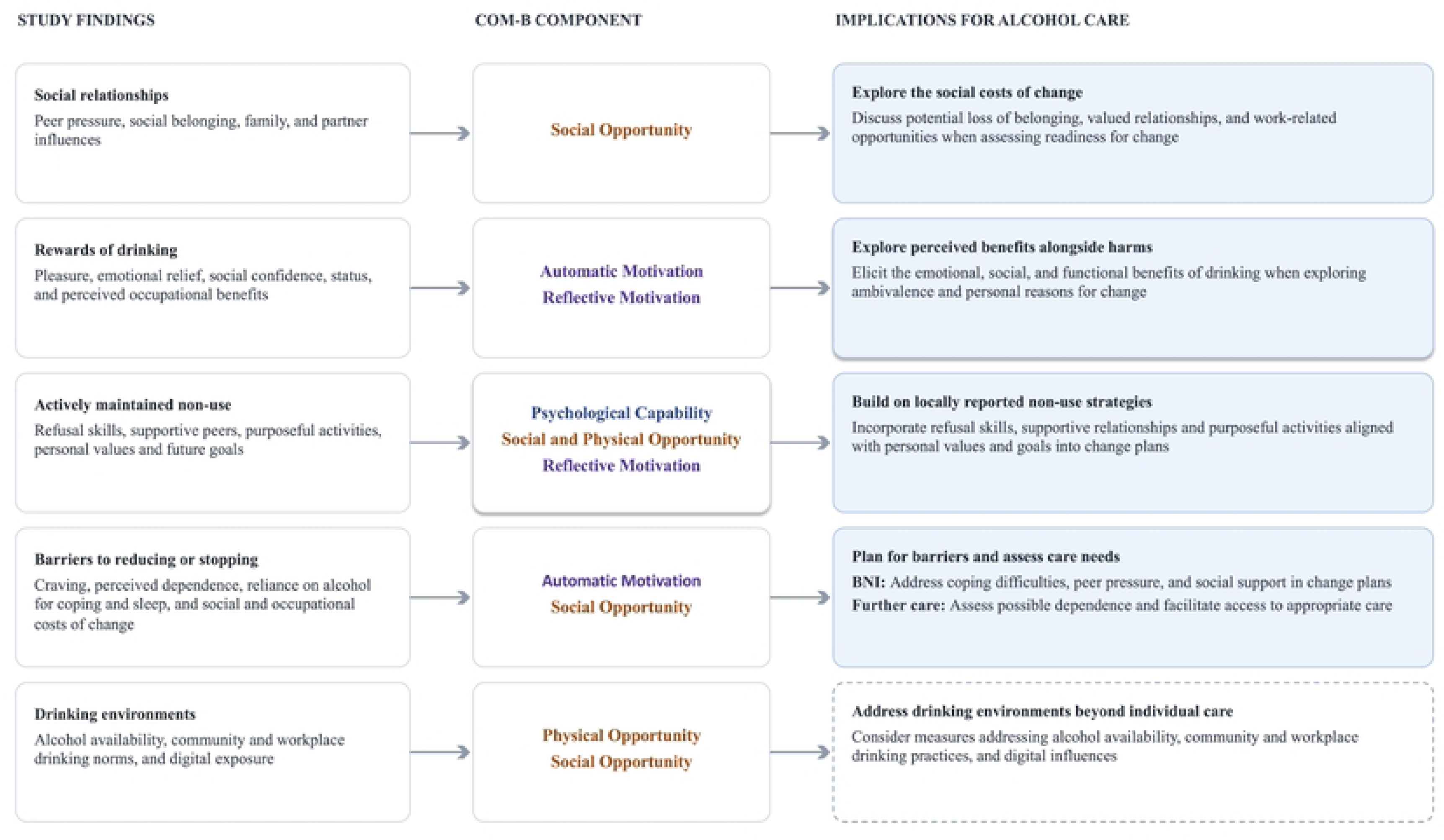
From determinants of alcohol use and non-use among young people to implications for brief alcohol interventions and broader alcohol care

Social relationships encouraged alcohol use but also shaped whether non-use or attempts to reduce or stop drinking were socially viable. Previous Tanzanian studies have linked alcohol initiation to peer persuasion, modelling, and the desire to fit in, and continued use to friendship-building and socialising with drinking peers (13,16). Our findings extend this evidence by showing that supportive relationships reinforced non-use, whereas changing an established drinking pattern could disrupt belonging and threaten access to social and work-related networks organised around alcohol. Qualitative studies among British youth similarly indicate that accepting friendships and alcohol-free activities can support non-drinking or lower-risk drinking, while evidence from Nigeria shows that temporary abstinence and moderation require young people to negotiate peer pressure through explanations and assertions of personal choice (21–23). Although Seekles et al. did not identify social rejection for refusing alcohol (16), this difference might reflect differences between declining alcohol on a particular occasion and changing an established drinking pattern. From a COM-B perspective, the social environment may shape motivation to change by making continued drinking a means of preserving belonging and access to valued relationships and opportunities. A BNI could therefore place greater emphasis on the potential social costs of reducing or stopping drinking, particularly the anticipated loss of belonging, valued relationships, and work-related opportunities, when exploring readiness for change and identifying feasible strategies. Social network-based alcohol treatments have also addressed social influences on drinking by helping individuals develop supportive non-drinking relationships and involving others in behaviour change (24,25).

Alcohol appeared to have both rewarding and instrumental value for young people, providing pleasure and emotional relief while also being perceived as facilitating confidence, social interaction, and, for some, occupational functioning. These findings align with established social, enhancement, and coping motives for drinking among young people (26,27), and qualitative evidence on alcohol’s perceived social and emotional benefits (19,28). Similar benefits have been reported among adolescent boys and young men in Northern Tanzania (16). Within COM-B, pleasure and emotional relief reflected Automatic Motivation, while beliefs about alcohol’s social and functional benefits reflected Reflective Motivation. These findings may help explain why awareness of alcohol-related harms does not necessarily diminish the appeal of drinking when alcohol remains rewarding or is perceived as serving a valued purpose. Expectations that alcohol produces desirable effects are potentially modifiable; a meta-analysis of expectancy-challenge interventions found modest reductions in alcohol consumption and positive expectancies, including those related to sociability, confidence and tension reduction (29). For BNIs, these findings could inform discussions of ambivalence by more explicitly exploring the perceived emotional, social and functional benefits of drinking alongside its harms. Beyond BNIs, expectancy-challenge approaches may offer opportunities to address beliefs that alcohol enhances confidence, social interaction and emotional well-being, although their suitability for young people in Northern Tanzania requires further investigation.

Our findings suggest that non-use was actively maintained within young people’s everyday social contexts, rather than simply representing the absence of alcohol use. This interpretation is consistent with studies showing that young non-drinkers actively negotiate alcohol offers, peer pressure, and drinking situations (22,30). In our study, non-use was supported not only by personal values, goals, and anticipated consequences, but also by strategies for navigating drinking situations, relationships in which non-use was accepted, and purposeful activities.

Similar evidence from other settings shows that social networks, valued identities, and commitments to education, sport, and other activities can support continued non-drinking (31–33) . COM-B mapping suggests that refusal skills (Capability), supportive relationships and purposeful activities (Opportunity), and personal values and goals (Motivation), supported continued non-use, allowing young people to avoid or navigate drinking influences. These locally reported strategies for sustaining non-use, including ways of refusing alcohol, maintaining supportive relationships and engaging in purposeful activities aligned with young people’s values and goals could inform existing BNI change plans.

Related approaches have been incorporated into brief motivational interventions addressing young people’s everyday activities and future goals (34) , while supplementary sessions promoting rewarding alcohol-free activities have also been explored (35) , suggesting further options to consider when optimising BNIs for young people.

Barriers to reducing or stopping alcohol use extended beyond the factors that encouraged drinking. Craving, difficulty sleeping or functioning without alcohol, and continued involvement in alcohol-using social and work networks could make it difficult to reduce or stop drinking, even when young people wanted to change. Periods of inactivity and associated distress could also reinforce drinking as a way of coping. Change may also carry social consequences when drinking is embedded within peer relationships and everyday environments, while alcohol availability and permissive drinking contexts can reinforce established drinking practices (36,37). Within COM-B, the role of Automatic Motivation and Social Opportunity suggests that willingness to change alone may not be enough when craving, functional reliance, and social or economic constraints make change difficult. For BNIs, these findings suggest that change planning could more explicitly address anticipated difficulties in reducing drinking, including identifying alternative coping strategies, anticipating peer pressure and drawing on supportive relationships. Related approaches have been incorporated into motivational interventions involving individualised coping-skills training (38) and consideration of peer influences and social support (10). Given evidence that greater alcohol-problem severity may attenuate responses to brief interventions (39), reports of craving, reliance on alcohol for daily functioning and perceived inability to stop highlight the importance of further assessment for possible alcohol dependence and access to appropriate care, consistent with WHO guidance on the assessment and management of substance use disorders (40). Beyond individual BNIs, the reported ease of alcohol access reinforces the relevance of WHO-recommended measures to regulate alcohol availability, including outlet density, licensing and hours of sale (5).

A key strength of this study was the inclusion of young people who use and who don’t use alcohol, enabling exploration not only of factors influencing alcohol use but also those supporting non-use and barriers to reducing or stopping drinking. Purposive maximum-variation sampling included participants across different social, educational, occupational, and residential contexts, while inductive analysis allowed participants’ experiences to shape the findings before codes were mapped to COM-B.

The findings should nevertheless be interpreted within the study context. Participants were recruited from two councils in one region of Tanzania, which may limit transferability to young people in other settings, and accounts of alcohol use and related experiences may have been influenced by recall and social desirability. Mapping inductively derived codes to COM-B also required interpretive judgement, particularly where influences could plausibly operate across more than one domain.

## Conclusion

Alcohol use among young people in northern Tanzania was influenced by peer relationships, social expectations, alcohol availability and the perceived benefits of drinking. However, the experiences of non-users showed that exposure to these influences did not necessarily lead to alcohol use, particularly where young people had supportive relationships, clear personal goals and strategies for resisting social pressure and engaging in purposeful activities. For those who drank, changing established drinking patterns could be particularly challenging when alcohol served important emotional or social functions or when stopping threatened valued relationships and livelihood opportunities. These findings suggest that optimising BNIs could involve exploring the perceived benefits and consequences of drinking, recognising the potential costs of change, and drawing on locally identified strategies for sustaining non-use as well as anticipating difficulties and identifying coping strategies and supportive relationships when planning behaviour change. They also indicate that some barriers may require responses beyond a BNI, including further assessment and appropriate care where alcohol dependence is suspected, and complementary measures addressing alcohol availability and drinking practices in communities and workplaces.

## Declarations

### Ethics approval and consent to participate

Ethical approval for this study was obtained from the Kilimanjaro Christian Medical University College Research Ethics Committee (Certificate No. 2708) and the National Institute for Medical Research, Tanzania (NIMR/HQ/R.8a/Vol.IX/4839). Written informed consent was obtained from all participants before the interviews.

### Authors Contribution

Conceptualisation: WCM, RNP, FJM, CAS, JRNV, BTM, SEM.

Methodology: WCM, AM, EK, SEM, FJM, RNP, CAS, BTM

Investigation: AK, WCM, RN.

Data curation: AK, RN, WCM, AM. Formal analysis: WCM, AM, FJM, RN.

Supervision: FJM, AM, CAS, BTM, JRNV, SEM.

Writing – original draft: WCM, AM.

Writing – review and editing: WCM, AM, FJM, RNP, AK, RN, EK, JRNV, CAS, BTM, SEM

### Data Availability

The qualitative interview data underlying this study are not publicly available due to ethical and confidentiality considerations, as participants shared sensitive personal experiences and contextual information that could potentially enable identification. Relevant excerpts supporting the findings are included in the manuscript. Requests for access to de-identified data may be directed to the KCMC University Research Review and Ethics Committee at.

## Acknowledgement

The authors gratefully acknowledge the young people who participated in this study and generously shared their experiences and perspectives on alcohol use and non-use.

## List of Abbreviations

BNI: Brief Negotiational Intervention
COM-B: Capability, Opportunity, Motivation and Behaviour
C-PC: Psychological Capability
LATRA: Land Transport Regulatory Authority
MI: Motivational Interviewing
M-AM: Automatic Motivation
M-RM: Reflective Motivation
O-PO: Physical Opportunity
O-SO: Social Opportunity
WHO: World Health Organization

## Supporting Information Caption

**<u>S1 Appendix</u>.** Supplementary tables containing illustrative quotations supporting the study findings

**Supplementary Table S1**. Illustrative quotations supporting COM-B mapping of factors influencing alcohol use among young people

**Supplementary Table S2**. Illustrative quotations supporting COM-B mapping of factors supporting alcohol non-use among young people

**Supplementary Table S3**. Illustrative Quotations Supporting COM-B Mapping of Barriers to Reducing or Stopping Alcohol Use Among Young People

**<u>S2 Appendix</u>**. Consolidated Criteria for Reporting Qualitative Research (COREQ) 32-item checklist.

